# Integrating participatory music into a psychosocial support group for the mental health of Global Majority postnatal women in South East London: intervention co-development and evaluation

**DOI:** 10.64898/2026.12.08.26369677

**Authors:** Lottie Anstee, Erica Breuer, Belinda Graham, Katie Rose M. Sanfilippo, Namvula Rennie, Juliet Firth, Toyin Adeyinka, Malik B. Jeng, Lauren Stewart

## Abstract

Women from Global Majority backgrounds in the United Kingdom continue to experience mental health inequalities during the perinatal period, including lower access to services, poorer treatment quality and limited culturally informed support options. Creative interventions, such as musical activities, could offer culturally meaningful community-based support, but they are rarely developed by, with and for Global Majority women. This study aimed to co-develop and evaluate an intervention combining musical activities and facilitated discussion to support the mental health of Global Majority postnatal women living South East London, in collaboration with a local voluntary sector organisation (Mindful Mums, South East London Mind). The co-development process involved eight formative focus groups and interviews (*n* = 14), three participatory Theory of Change workshops (*n* = 16) and various stakeholder and facilitator meetings. Six cohorts of the final Tune into Motherhood intervention were delivered over a 15-month pilot to 31 women. Quantitative data was gathered on participants’ demographics, Recovering Quality of Life (ReQoL-10) scores, attendance and feedback. One interview and four focus groups were held with intervention participants and facilitators (*n* = 12) to qualitatively explore their experiences.

Women attended an average of three out of five sessions. Results showed a potentially beneficial effect of the intervention on recovery-focused quality of life (*t*(21) = 3.211, *p* = .002), as measured on the ReQoL-10. 60% of women had clinical mental health symptoms at the start of the intervention, but this reduced to only 14% of women at the end of the intervention. Descriptive statistics from the feedback forms and a reflexive thematic analysis of the qualitative evaluation data demonstrated the acceptability and diverse benefits of the group, with women feeling happier, better able to cope, less isolated, more confident and equipped with skills to use in their daily life. It was important for participants that the group was exclusively for Global Majority women, was delivered by lived experienced facilitators, involved space for discussions around culture and offered alternative mediums for expression. Several recommendations for improvement were also explored regarding visibility and marketing language. This research demonstrates the potential benefits of participatory music-based interventions that are (1) developed by, with and for Global Majority women and (2) integrated into existing voluntary sector services. Future work could consider these principles during the development of other music-based interventions for perinatal mental health.

## Introduction

Many women across the United Kingdom (UK) experience mental health inequalities during the perinatal period, which encompasses pregnancy and the year after birth [1, 2]. These inequalities are widespread among women who are socioeconomically deprived, from Global Majority ethnicities or born in non-English speaking countries [1–3]. In particular, Global Majority women are more likely to develop a perinatal mental health condition [4] and less likely to access relevant services, have their disorder recognised or be offered adequate treatment [2, 5]. Evidence also suggests that women from Global Majority backgrounds have a significantly higher risk of maternal mortality when compared with White British women [1, 6, 7]. In this paper, we use the term Global Majority to refer to those who identify as Black, African, Asian, Brown, Mixed-heritage or indigenous [8], while recognising the significant diversity of cultures and heterogeneity of experiences encompassed in this term.

Research has highlighted various sociocultural, organisational and structural barriers to care among different communities of Global Majority women. Black immigrant women in the UK have reported that isolation, lack of support, discrimination and poverty may be factors contributing to their perinatal mental health challenges, particularly when adjusting to a new culture without nearby family networks [9]. Difficulties around managing conflicting cultural norms were particularly prevalent in the experiences of Chinese and South Asian women living in the UK [10–12]. Additionally, participants across several studies described how cultural expectations of motherhood and the perceived need to be strong reduced their likelihood of seeking help [11, 13], while many feared judgement about their capability as a mother due to mental health stigma [14, 15]. Symptoms may also be dismissed due to a lack of awareness in certain sociocultural contexts and difficulties translating mental health terminology [11, 15], leaving many women unaware of perinatal mental health support options [14]. For example, women from West African contexts felt that perinatal mental health conditions did not manifest in their home countries [16].

In addition to directly dismissive or discriminatory experiences of healthcare [11, 15], difficulties navigating complex systems, limited transparency, inconsistent care, long waiting times, lack of cultural sensitivity and unfulfilled promises can create feelings of mistrust [14]. Many Global Majority women described using informal coping strategies such as self-reliance, positive thought strategies, family networks and faith to navigate mental health challenges [9, 11, 13]. A sense of community enabled women, at some level, to mirror the social support they would have received in their home country and connect with their cultural traditions regarding motherhood [9]. Women’s relationships with their children also provided a sense of pride and joy [16]. However, family support structures were not always beneficial: several women, especially within South Asian communities, described fractured intergenerational relationships, discriminatory responses, challenges with in-laws and a feared lack of privacy [11, 12, 14].

Peer support and community-based voluntary sector groups have also been described by Global Majority women as safe, validating and culturally respectful [11]. Research suggests that Global Majority women desire support from individuals who are empathic, flexible, accepting and consistent [14] and ideally from a similar background or with sufficient cultural awareness [15, 17]. Strengths-based approaches to care that centre culture, faith, community and other assets of women’s identities could offer more sensitive support and mitigate challenges related to cultural dissonance [16, 18]. Indeed, interventions tailored to Global Majority experiences were found to be particularly meaningful [17]. Whether integrating cultural context into existing approaches or developing new interventions, opportunities to explore the impact of culture on mental health and motherhood and connect with other women through shared experiences may be key to addressing perinatal health inequalities [17]. Recommendations to support this approach include greater partnership with voluntary and community organisations, increased cultural competency and opportunities to develop greater trust between professionals and women through trauma-informed care [19].

Although community-based interventions could be key to enhancing culturally informed perinatal care, they are rarely developed by, with and for Global Majority women [20, 21], so retain substantial ethnic disparities in their availability and utilisation [22]. Research and policy recommendations have begun to acknowledge the potential contribution of creative interventions, such as musical activities, theatre, art and storytelling, in tackling these prevailing health inequalities through a focus on cultural assets [23]. Small-scale qualitative studies have identified how creative activities can facilitate conversations around mental health, encourage expression and personal reflection, reduce stigma and isolation, promote resilience and agency, enhance identity and boost wellbeing among various communities impacted by health inequalities [24–26]. In this sense, the arts may connect individuals with protective health factors through “accessible, comparatively affordable and socially engaged ways” [27, p.12]. Creative approaches to health are also well-suited to co-production, enabling interventions to reflect the lived experiences, traditions and heritages of underserved communities [13]. In this way, creative interventions can focus on the strengths and assets of Global Majority cultures, such as their rich heritages of musical participation [28].

In the UK, some recent evidence has explored how music-based interventions can support wellbeing and address disparities during the perinatal period [29, 30]. In a survey of parents attending musical care activities during the beginning of life, various positive benefits were reported, including increased confidence, enjoyment, relaxation and community [30]. However, several barriers related to financial accessibility, lack of awareness and limited cultural or social fit were also noted [29]. Many existing music-based interventions for perinatal mental health have reported samples with limited diversity regarding educational attainment, socioeconomic status and ethnicity [31, 32]. There has also been a lack of engagement with the lived experiences and preferences of Global Majority women to explicitly address perinatal health inequalities. Therefore, evidence is limited on what culturally informed music-based interventions could involve, as well as their potential acceptability and impact for Global Majority perinatal women as an alternative or addition to other healthcare provision.

This study aimed to co-develop an intervention combining musical activities and facilitated discussion to support the mental health of Global Majority postnatal women living in and around the London borough of Lewisham, UK. This was conducted through a series of formative focus groups and interviews [13], participatory Theory of Change (ToC) workshops and various stakeholder and facilitator meetings. This paper also details a preliminary mixed methods evaluation of the final intervention, which was named Tune into Motherhood.

## Methods

### Setting

Lewisham is located within South East London and is one of several boroughs with a high level of ethnic diversity: 26.8% of its residents identify as ‘Black, Black British, Black Welsh, Caribbean or African’ and 9.0% identify as ‘Asian, Asian British or Asian Welsh’ [33]. Global Majority communities across the borough continue to experience significant health inequalities, as emphasised in the Birmingham and Lewisham African Caribbean Health Inequalities Review (BLACHIR) [34]. The review identified lower rates of mental health treatment, higher rates of several long-term physical health conditions and poorer socioeconomic circumstances for Black African and Black Caribbean populations.

Tune into Motherhood was developed through a collaboration with the Diversity Matters service of Mindful Mums, South East London (SEL) Mind. Diversity Matters offers five-week peer support groups for Global Majority women with an infant aged 0-12 months. Sessions incorporate facilitated discussion and psychoeducation on various relevant postnatal topics, alongside mindfulness and peer support. Each group is led by trained facilitators and volunteers with Global Majority heritage and personal experience of motherhood. SEL Mind remain the delivery partner for the project.

### Design

Table 1 details the activities undertaken during the two stages of this research project.

**Table 1.** The key stages of the research methodology and their aims.

| Research stage | Research activity | Dates | Purpose |
|---|---|---|---|
| Intervention co-development | Four advisory board meetings | Jan 2023 to May 2024 | To understand existing perinatal music services, discuss possibilities for collaboration and integrate diverse expertise on developing an intervention for Global Majority women |
|  | Eight focus groups and interviews | Sept 2023 to Sept 2024 | To explore the perinatal lived experiences, coping strategies and musical preferences of 14 African, Caribbean and Mixed heritage women in South East London to inform the intervention development [13] |
|  | Three ToC workshops | Feb 2024 to March 2024 | To co-develop a ToC for the project which describes the impact, pathways to impact, facilitators, barriers and components of a potential music-based intervention for Global Majority perinatal women in Lewisham |
|  | Pilot sessions of the content | Jan 2024 to July 2024 | To determine the most effective way to incorporate music into the existing Diversity Matters provision through trialling |
|  | Facilitator meetings | July to August 2024 | To finalise the intervention content and structure based on the formative research |
| Preliminary evaluation | Mixed methods evaluation | Sept 2024 to Dec 2025 | To assess the feasibility, acceptability, potential benefits and challenges of the intervention from the perspectives of participants and facilitators |

### Formative advisory board meetings, focus groups and interviews

Eight stakeholders participated in one or more of the four interdisciplinary advisory board meetings alongside the project team, including a researcher, healthcare professional, consultant on community co-development and several leaders of existing perinatal music organisations. As well as providing project updates, meetings explored the target community for the project, potential partner organisations and locations, recruitment of music facilitators, what the co-development process would look like, how to achieve long-term sustainability and various logistical considerations. Several other meetings and training days were held during this period to learn from existing perinatal music interventions and connect with potential delivery partners, including an initial meeting with Mindful Mums. The methodology and outcomes of the eight formative focus groups and interviews, which were also conducted during this time, are described in detail by Anstee et al. [13].

### ToC workshops

ToC describes how complex interventions bring about change through a logical sequence of intermediate outcomes [35]. We used participatory ToC to co-develop a framework for Tune into Motherhood and map the contextual factors for implementation within Global Majority communities. This involved creating a roadmap of the intervention’s impact, outcomes, assumptions and key activities (see Table 2 for definitions).

**Table 2.** Key definitions relating to ToC, adapted from De Silva et al. [35].

| Key word | Definition |
|---|---|
| Impact | The real world change the intervention is contributing to |
| Long-term outcomes | The final outcomes that the intervention can change on its own |
| Short- and medium-term outcomes | The intended results of the intervention, which must occur for the long-term outcomes and impact to be achieved |
| Assumptions | The external conditions beyond the control of the project which may impact the outcomes of the intervention |
| Key activities | What needs to be done to move from one outcome to the next, including intervention components and implementation strategies |

Sixteen stakeholders participated in one or more of the three participatory ToC workshops, including eight academic researchers, two staff members from local perinatal organisations, two members of local perinatal networks, two lived experience community members, one music practitioner and one staff member from a music organisation. Participants were purposively selected for their relevant expertise through the project team’s existing networks. Each ToC workshop was held on Zoom and lasted approximately two hours. Stakeholders began by brainstorming the potential opportunities for and barriers to developing and implementing a participatory music-based intervention for the perinatal mental health of Global Majority women in Lewisham. A backwards mapping approach was then used, where participants first discussed the desired impact and long-term outcomes of the project, followed by the potential short- and medium-term outcomes. Finally, the necessary activities required to achieve the outcomes and impact were discussed. A detailed workshop agenda is included in S1 Appendix.

Each workshop included a mixture of small group and whole group discussions, supplemented by written input on an online collaborative workspace (Mural) and the Zoom chat. The workshops were moderated by EB (an experienced ToC facilitator) and small group discussions were facilitated by several other project team members. The workshops were video recorded and a research assistant (JF) ensured that all ideas were noted on the Mural board. EB compiled the notes from the Mural board into thematic groups, rephrasing them to align with either an assumption, activity or outcome. The various ideas were then logically ordered to develop a draft ToC, with assumptions mapped onto activities and activities mapped onto outcomes. The draft ToC was iteratively refined during the final workshop, ongoing internal meetings and subsequent individual meetings with key stakeholders.

### Intervention development process

An experienced music facilitator from a Global Majority background (NR) was recruited through existing connections with the research team. NR attended the Diversity Matters group from January 2024 to observe the sessions and pilot certain musical activities with the participating women. Subsequently, over July and August 2024, there were extensive in-depth discussions between NR and the existing Diversity Matters facilitator to develop the musical and somatic content. A blend of somatic mindfulness activities and musical repertoire across different genres was incorporated into the existing group format to reflect and align with the topics that Diversity Matters covers from a psychosocial perspective.

The discussions were guided by the outputs from the ToC workshops and the formative focus groups and interviews [13], in addition to the facilitators’ reflections from the pilot stage and informal participant feedback. The facilitators used their different areas of expertise to develop a model of how Tune into Motherhood could work in practice, including the different session topics, most effective structure and relationship between activities. Since September 2024, the content has continued to be iteratively evaluated, amended and added to over time based on women’s responses and the activities that they resonate with most.

### Intervention evaluation

A preliminary evaluation of Tune into Motherhood was conducted between September 2024 and December 2025. Table 3 details the data collection methods used to evaluate the intervention.

**Table 3.** Quantitative and qualitative evaluation data collected.

| Type of data | Data collected | Details and timescale |
|---|---|---|
| Quantitative data | Participant demographic characteristics | Referral questionnaire for Mindful Mums services |
|  | Recovering Quality of Life (ReQoL-10) score | Paper questionnaires at the first and last session |
|  | Likert scale and free-text feedback form questions | Paper questionnaire at the last session |
|  | Attendance | Logged by facilitators each week |
| Qualitative data | One interview with a participant post-intervention | Run online in October 2024 by TA, a community leader from the project team (lasted 20 minutes) |
|  | Three focus groups with participants post-intervention | Run in-person in January 2025 (*n* = 2), October 2025 (*n* = 3) and December 2025 (*n* = 3) by LA and a Diversity Matters volunteer (lasted 15-63 minutes, average of 36 minutes) |
|  | One focus group with facilitators/coordinators | Run online in March 2025 (*n* = 3) by LA (lasted 50 minutes) |

Standard feedback forms created by SEL Mind were used to evaluate the group through a series of 11 Likert scale questions, rated from Strongly Agree to Strongly Disagree. In addition, three open-ended questions were used to ask about the most useful and least useful components of the intervention and whether women had any other improvements or feedback. This was supplemented by pre- and post-intervention Recovering Quality of Life (ReQoL) scores, which assess the recovery-focused quality of life of individuals experiencing mental health difficulties [36]. The short 10-item version asks participants to rate statements related to daily activities, belonging, autonomy, hope, self-perception and wellbeing. The ReQoL-10 is scored out of 40, with scores of 24 or lower being indicative of clinically concerning mental health symptoms. An increase of 5 points or more denotes a clinically reliable improvement exceeding the maximum measurement error. An initial set of anonymised data was accessed on 19 December 2025 and the final set of anonymised data for analysis was accessed on 24 November 2026.

Furthermore, a total of 12 intervention participants and facilitators participated in an interview or focus group about their experiences of Tune into Motherhood. Interview and focus group participants were recruited at the end of each cohort, between 9 October 2024 and 10 December 2025, by the session facilitators and SEL Mind staff. Semi-structured question guides were created by the project team by reviewing the ToC and previous literature. Questions explored the content of the sessions, outcomes of the intervention, impact of including music, extent of cultural inclusion and logistical considerations. The full question guides can be found in S2 Appendix. All interviews and focus groups were audio or video recorded on Microsoft Teams with automatic transcription.

The participant demographics, ReQoL scores and feedback forms were analysed using descriptive statistics and *t*-tests. The quantitative analysis was completed using R [37]. LA conducted a reflexive thematic analysis of the participant and facilitator focus groups, interviews and open-ended feedback form responses following guidance by Braun and Clarke [38–40]. After familiarisation with the data and initial reflexive note taking, the responses were systematically coded line-by-line in NVivo [41] to identify salient features of participants’ experiences through implicit and explicit interpretations. These codes were aggregated to form a set of themes and subthemes evident across the participant and facilitator narratives, which were iteratively refined through further reference to the transcripts.

We recognise that our own lived experiences shaped how we approached this project. Four of the authors are researchers with backgrounds in neuroscience, public health, music or psychology. The remaining authors include a service manager, facilitator, research assistant, local community leader and project manager, of which three are from Global Majority backgrounds. Eight identify as women and one identifies as male. Some of the authors have experience of parenthood with children of varying ages. In particular, the influence of LA’s positionality as a White British psychology researcher without lived experience of motherhood was reflected on during the analysis and discussed during regular project meetings. This collaborative approach ensured that interpretations were appropriately contextualised and enabled participant feedback to be iteratively incorporated to improve the intervention.

### Ethics statement

This project was approved by the Ethics Committee of the Psychology Department at Goldsmiths, University of London, on 29 June 2023 and the University of Roehampton Research Integrity and Ethics Committee on 16 October 2025. All research participants provided written informed consent after reviewing a participant information sheet, which included information on data confidentiality and right to withdraw. Focus group and interview participants received a thank you voucher for their time. This paper follows the checklist for reporting ToC in public health interventions [42] and the Template for Intervention Description and Replication (TIDieR, see S3 Appendix) [43].

## Results

### The ToC workshop outputs

The final ToC map is presented in Fig 1 to provide a high-level overview of the intervention’s programme theory, including the outcomes pathway and key intervention activities. The map distinguishes between the components of the intervention that were subsequently implemented as part of Tune into Motherhood and those that were not fully achieved due to limitations in the available project resources.

**Fig 1.**
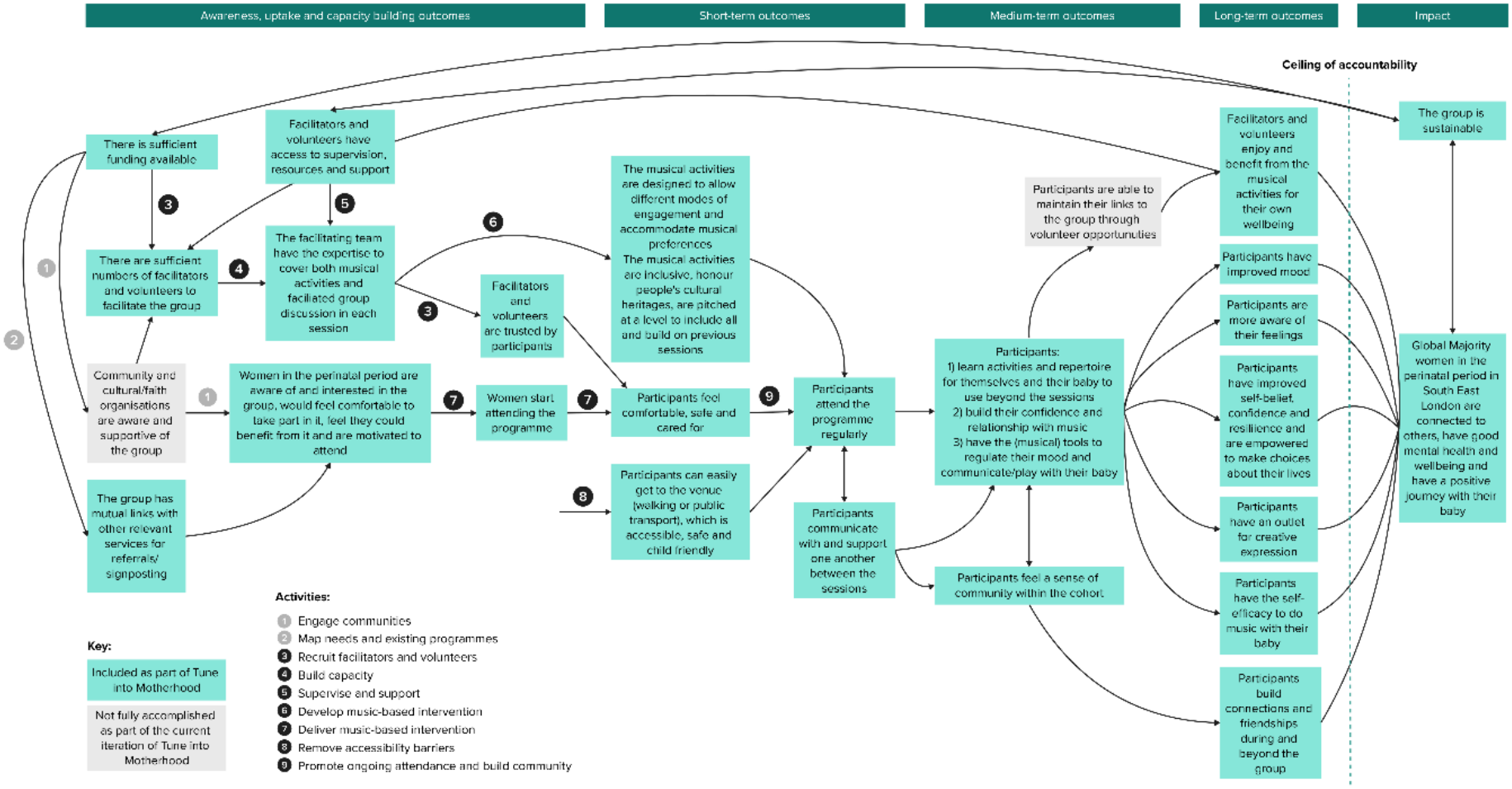
ToC map for the intervention.

The initial ToC discussions highlighted several opportunities afforded by a potential music-based intervention for the perinatal mental health of Global Majority women in Lewisham, including creating a safe space where women could feel understood, combining music with creative activities and developing bespoke culturally relevant content. Collaboration was also considered to be a key enabler of intervention feasibility by integrating the intervention into an existing service. However, various barriers were also considered: for example, women might feel intimated by the use of musical content, lack trust in the healthcare system, have negative perceptions of mother and baby groups or follow specific cultural traditions around the disclosure of mental health conditions. Based on these discussions, 11 key principles of Tune into Motherhood were created, as presented in Fig 2.

**Fig 2.**
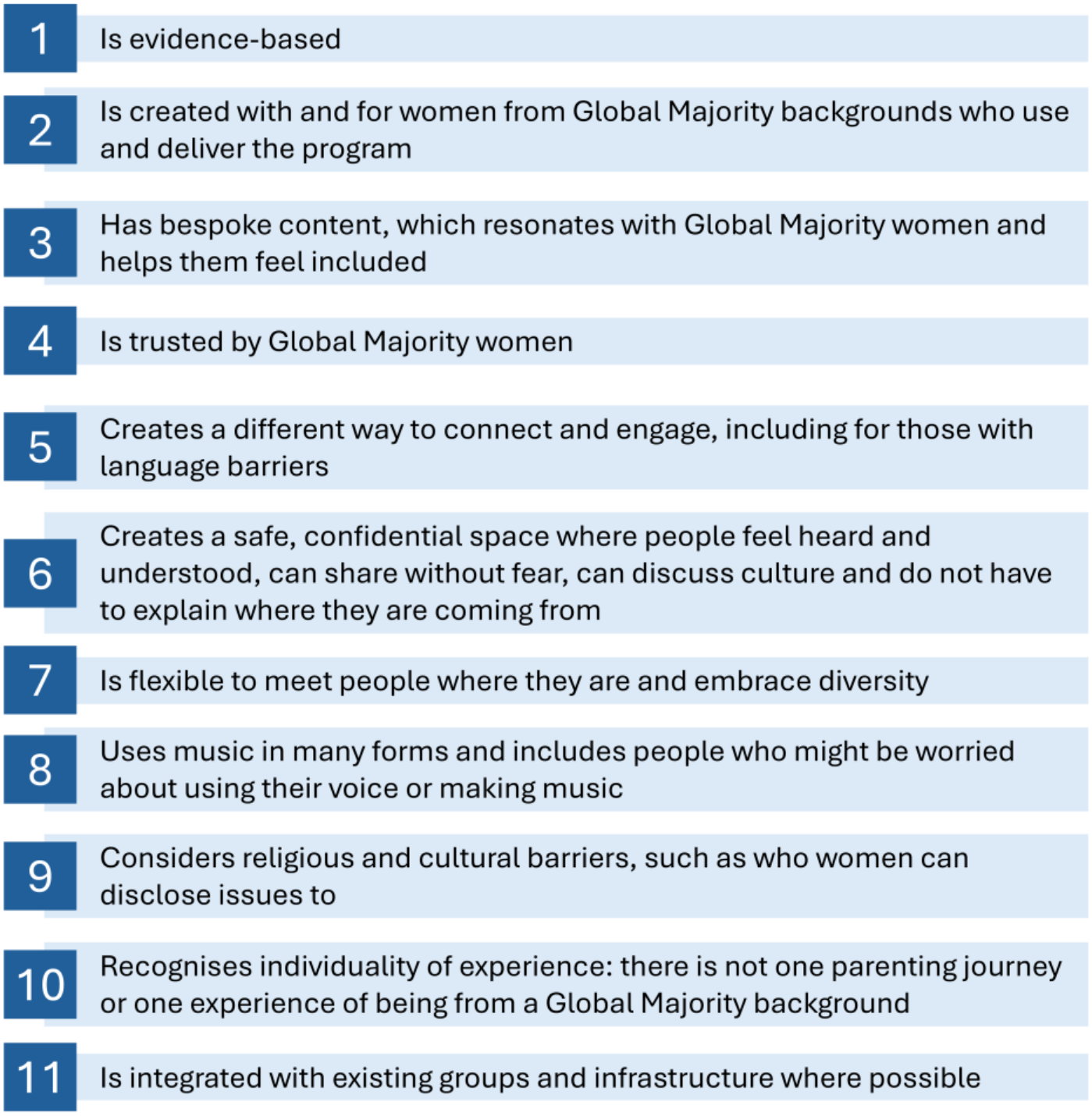
The key principles of Tune into Motherhood.

ToC stakeholders also considered the various activities necessary to achieve the short-, medium- and long-term outcomes of the intervention (as mapped out in Fig 1). These activities included marketing (such as flyers, engaging with local communities, exploring referral pathways and using social media), mapping the existing needs of local women [13], building capacity (such as recruiting, training and supervising additional facilitators) and considering the group’s accessibility. The resulting Tune into Motherhood intervention and its specific activities (see below and S3 Appendix) were informed by the ToC.

### Characteristics of the Tune into Motherhood intervention

Tune into Motherhood is an ongoing group-based, face-to-face intervention offering weekly sessions lasting 1.5 hours. Each cohort lasts five weeks and is held in a different child-friendly community centre or family hub across Lewisham. Women can be referred by healthcare professionals or self-refer and do not need to have poor mental health or a diagnosis to participate. All participants are from a Global Majority ethnicity and have an infant aged 0-12 months. Sessions are advertised through flyers at community centres and other local venues, contacts with local perinatal services, social media and other online resources (such as websites, apps and forums). Two Global Majority facilitators run each session: one is a trained musician with experience in music workshop facilitation and one is a Diversity Matters facilitator with training in group psychosocial interventions. The group is typically supported by one or more volunteers.

Based on the expected long-term outcomes of the ToC map, the existing aims of the Diversity Matters intervention and the facilitator discussions, five key goals for Tune into Motherhood were developed. These are:

1. Enhance mental wellbeing, self-belief and confidence
2. Build a sense of community, friendship and mutual support that lasts beyond the sessions
3. Foster a stronger bond between women and their infants
4. Provide practical self-care tools and musical repertoire that women can use beyond the sessions for themselves and their infants
5. Empower women and signpost them to other medical, wellbeing and creative services

To achieve these outcomes, sessions are carefully curated to balance the musical and psychosocial components. Each week focuses on a different topic related to motherhood, such as relationships, coping with stress, identity or self-care. Through group discussion and creative tasks, participants are invited to share their experiences and learn various coping tools for navigating the challenges of motherhood, including mindfulness, practical support, thought-based strategies and songs. The inclusive and accessible musical content is intended to enable different levels of participation, building confidence and ownership across the sessions. The musical activities include learning songs, meditation while listening to music, sound games, poem writing and creating a shared playlist.

The session structure is flexibly adapted to the needs of the women each week, but typically begins and ends with a musical activity and creative check-in. The musical content is carefully integrated with the facilitated discussion to introduce session topics, offer alternative modes of expression and amplify some of the intervention’s outcomes related to connection, mood enhancement, empowerment and coping. For example, a relaxing song about relinquishing is used to spark ideas for a discussion about the expectations versus realities of motherhood, whereas creative check-ins encourage women to reflect more deeply on their personal wellbeing needs and strategies for coping with stress. More energetic songs and playful games are used to facilitate joy and build women’s creative confidence for a song-writing activity in week four. Additionally, suitable session timings and provision of refreshments aim to increase accessibility and promote ongoing attendance. A WhatsApp group chat is set up to encourage communication between the sessions.

### Intervention evaluation: quantitative data

During the 15-month intervention pilot, six cohorts of Tune into Motherhood were run. A total of 31 women took part in the intervention, averaging five participants per cohort. The average number of sessions attended was three out of five, with 45% attending four or more. Some participants did not provide demographic, ReQoL or feedback form data, so the total number of participants who were included in each aspect of the quantitative analysis is reported throughout. Of the participants who provided their age (*n* = 16), the average was 32.19 years old (*SD* = 5.76, range = 25–42). Table 4 provides the demographic characteristics of the sample and how they found out about the intervention, based on the 20 participants who provided responses to these questions.

**Table 4.** Demographic characteristics of the intervention participants (*n* = 20).

| **Demographic** | **Group** | **Count** | **Proportion (%)** |
|---|---|---|---|
| Gender | Female | 20 | 100% |
| Sexuality | Heterosexual | 19 | 95% |
|  | Bisexual | 1 | 5% |
| Ethnicity | Black African | 5 | 25% |
|  | Black British | 5 | 25% |
|  | Black Caribbean | 4 | 20% |
|  | White & Black African | 2 | 10% |
|  | Chinese | 2 | 10% |
|  | Any other Asian background | 1 | 5% |
|  | Other mixed background | 1 | 5% |
| Disability* | No disability | 13 | 65% |
|  | Mental health condition | 2 | 10% |
|  | Learning difficulty | 2 | 10% |
|  | Neurodivergent | 2 | 10% |
|  | Visual impairment | 1 | 5% |
|  | Long-term condition | 1 | 5% |
| Source | Word of mouth | 5 | 25% |
|  | Midwife | 4 | 20% |
|  | Health visitor | 4 | 20% |
|  | Children's centre | 2 | 10% |
|  | Other source | 2 | 10% |
|  | Search engine | 1 | 5% |
|  | Other healthcare professional | 1 | 5% |
|  | Social media | 1 | 5% |

\*Participants were able to select multiple disabilities.

When including all available ReQoL data, the average recovery-focused quality of life score increased from 24.53 (*n* = 30, *SD* = 6.18) in week one to 28.36 (*n* = 22, *SD* = 5.53) in week five, highlighting an improvement in mental health. 60% of women had clinical mental health symptoms at the start of the intervention (a ReQoL-10 score of 24 or less), but this reduced to only 14% of women by the end of the intervention. A Shapiro-Wilk test was used to confirm the normality of the ReQoL data from the 22 participants with no missing values (*W* = 0.970, *p* = .702). A one-tailed paired samples *t*-test demonstrated a statistically significant improvement in recovery-focused quality of life (*t*(21) = 3.211, *p* = .002) from a score of 24.27 (*SD* = 6.61) in week one to 28.36 (*SD* = 5.53) in week five, with a Hedges’ *g* of 0.656 suggesting a medium effect size.

Table 5 summarises the feedback form responses. An average of 94% of participants agreed with each statement. Additionally, 94% of respondents who rated their satisfaction with the service (*n* = 18) were highly satisfied.

**Table 5.** Participant responses to the intervention feedback form.

| **Feedback form questions** | **Strongly agree** | **Agree** | **Neutral** | **Disagree** | **Strongly disagree** | **Total (*n*)** |
|---|---|---|---|---|---|---|
| Since attending the course, I feel happier / more positive | 10 (45%) | 11 (50%) | 0 (0%) | 1 (5%) | 0 (0%) | 22 |
| Since attending the course, I feel better able to cope | 10 (45%) | 10 (45%) | 2 (9%) | 0 (0%) | 0 (0%) | 22 |
| Since attending the course, I feel less isolated | 13 (59%) | 6 (27%) | 2 (9%) | 1 (5%) | 0 (0%) | 22 |
| Since attending the course, I feel it has had a positive impact on my day-to-day life and wellbeing | 11 (55%) | 7 (35%) | 1 (5%) | 1 (5%) | 0 (0%) | 20 |
| Since attending the course, I feel more confident in myself / my parenting | 8 (36%) | 12 (55%) | 2 (9%) | 0 (0%) | 0 (0%) | 22 |
| By attending this course, I have learnt skills that I can take away and use | 6 (29%) | 14 (67%) | 0 (0%) | 1 (5%) | 0 (0%) | 21 |
| The course content was excellent and relevant to me | 10 (45%) | 11 (50%) | 0 (0%) | 1 (5%) | 0 (0%) | 22 |
| The facilitators were knowledgeable and welcoming | 15 (68%) | 7 (32%) | 0 (0%) | 0 (0%) | 0 (0%) | 22 |
| I felt listened to and treated with dignity | 15 (68%) | 7 (32%) | 0 (0%) | 0 (0%) | 0 (0%) | 22 |
| The support I received was right for me and met my needs | 14 (64%) | 7 (32%) | 0 (0%) | 1 (5%) | 0 (0%) | 22 |
| I would recommend this course to a friend | 12 (75%) | 3 (19%) | 0 (0%) | 1 (6%) | 0 (0%) | 16 |

*Note:* Not all percentages add to 100% due to rounding.

### Intervention evaluation: qualitative data

Two themes and eight subthemes were identified across the participant focus groups (FG1, FG2 and FG3), participant interview, facilitator focus group and qualitative feedback form data (see Fig 3).

**Fig 3.**
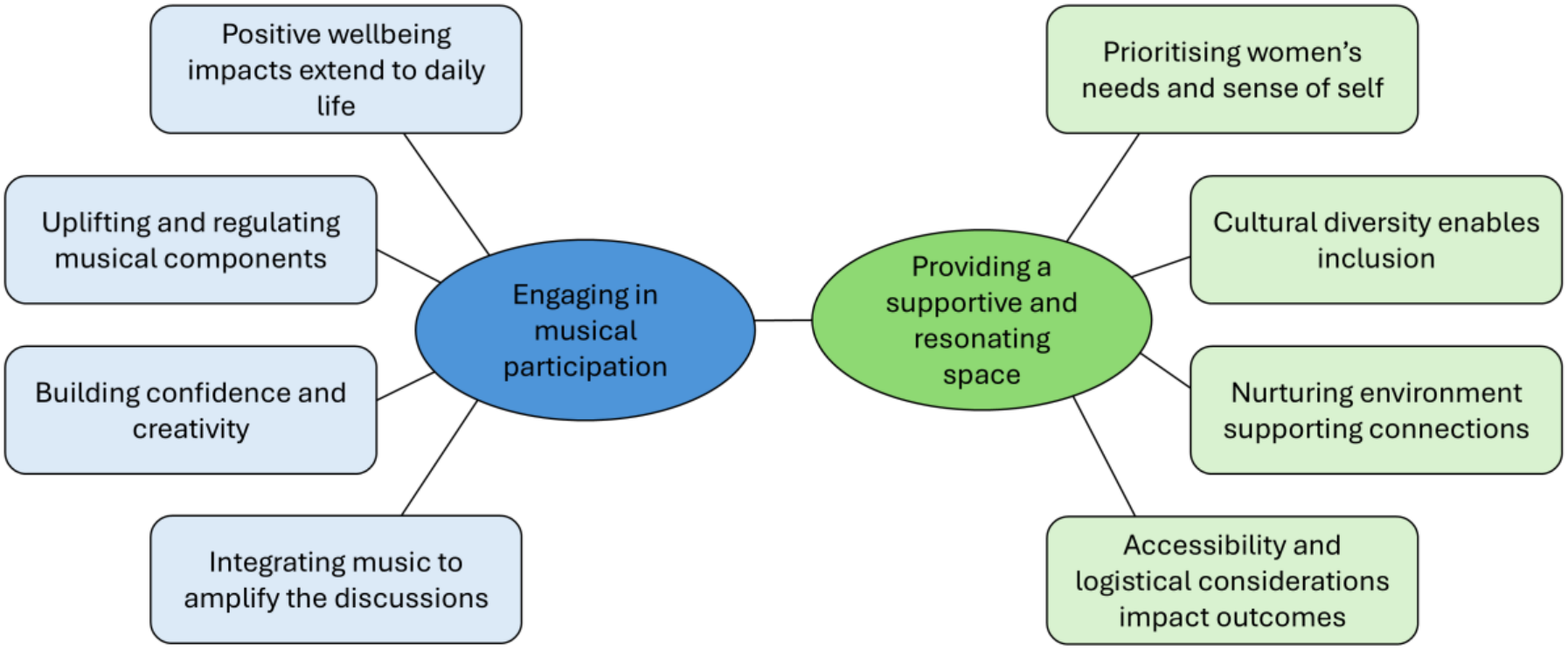
Themes and subthemes from the reflexive thematic analysis.

## 1 Engaging in musical participation

### 1.1 Positive wellbeing impacts extend to daily life

Participants described the intervention as enjoyable and something to look forward to, suggesting positive impacts on wellbeing and quality of life postnatally.

> “Everything was beneficial and I feel like as enjoyable as it could be” (FG1)

In addition to the sessions themselves providing a relaxing and regulating space, the various activities from the intervention became tools for participants to use at home.

> “[the] songs that we sang or things that we discussed or even advice from other people would stay in my mind for the rest of the week and keep your spirits high” (FG1)

For example, women used memorable songs to support their wellbeing and soothe their infants at home and incorporated additional self-care activities in their routines. This highlights the potential impact of the intervention on wellbeing between the sessions and beyond the end of the group, with some participants feeling inspired to take part in other local activities.

### 1.2 Uplifting and regulating musical components

Several participants signed up for the music-based group due to the benefits for their infants, so were surprised at how much they enjoyed the musical activities themselves. Different musical components had different impacts on participants: song writing was associated with a sense of pride and achievement, playlist creation was described as uplifting, music for mindfulness enabled a sense of grounding and singing fostered physiological feelings of release. Overall, participants described the musical components as freeing and relaxing, supporting them to connect with, express and regulate their emotional and physical state. The music was also soothing and calming for the infants, leading to visible changes in their demeanour during the sessions.

> “Music is so regulating for me … I remember describing it as: we don’t play until we feel safe and so music is a great way to hack that.” (Interview)

> “the music activities had such a powerful effect on the mums in that they really reconnected with their babies in those moments, the babies you could see were very visibly calm” (Facilitator FG)

### 1.3 Building confidence and creativity

Some participants described feelings of ambivalence or uncertainty towards the musical activities, perhaps due to a lack of confidence. Nevertheless, women highlighted how well-facilitated the musical components were, which negated any anxieties and enabled them to grow in confidence throughout the weeks.

> “I definitely didn’t expect to enjoy the singing aspect of it, but because it was fairly light, it was introduced in a really nice way and it was fairly simple.” (FG2)

Activities were introduced gradually, taught in an accessible way and felt natural, which removed any feelings of awkwardness in trying something new. Facilitators emphasised how they balanced a pressure-free environment with some challenge where appropriate. All activities were presented as an invitation to engage in participants’ preferred ways, but sessions increased in challenge over the weeks to provide a sense of accomplishment. For example, early sessions involved more vocal and somatic activities, which built up to co-creating a group poem.

> “the music side of things was something that the people might have hesitated with at the start, just for not knowing how it would land or felt a bit self-conscious going into it, but they quickly settled in and really, really enjoyed it” (Facilitator FG)

### 1.4 Integrating music to amplify the discussions

The incorporation of music into the existing discussion-based intervention enabled an alternative medium for expressing feelings and reflecting the topics explored each week.

> “we were repeating a poem and we had to put an emotion on the end of it and that would help you see how you’re feeling then” (FG3)

Beginning each session with music stimulated emotional release, elicited powerful memories and fostered deeper connections between participants, which were all enablers of the subsequent discussions.

> “they can be in a space together without having to force a togetherness, because they’re participating in something that’s enjoyable and they’re participating in it as a collective and as a community.” (Facilitator FG)

The music and somatic activities typically framed the sessions, offering a complementary perspective on the positive messages and coping strategies discussed. Although facilitators aimed to achieve an equal balance of each component, some participants wished for “more singing” (Participant feedback form), while others desired more time for discussion and learning about practical wellbeing tools.

## 2 Providing a supportive and resonating space

### 2.1 Prioritising women’s needs and sense of self

Women emphasised how Tune into Motherhood was unique in prioritising their needs and wellbeing, rather than focusing on their infants.

> “In other groups, you’re just there for the baby and just doing activities that are sensory for the baby or whatever, so we don’t really talk about how our week’s been or how were doing” (FG1)

The topics of discussion enabled women to reflect on their personal wellbeing, while the mindfulness activities and weekly check-ins encouraged self-awareness. Women also felt represented by the empowering lyrics, meaningful songs and curation of a group playlist incorporating their musical preferences. Facilitators flexibly delivered the content to adapt to women’s needs, including their different backgrounds and learning styles. Opportunities for individualising the content were enhanced by the different skillsets of the two facilitators.

Furthermore, sessions encouraged women to prioritise their own needs, such as incorporating down-time in their daily lives.

> “I think as a mum, you’re doing all the time and you’re not really thinking about yourself as much. I think, coming back from those sessions, I was like what do I really want or what do I need?” (FG3)

### 2.2 Cultural diversity enables inclusion

Although participants were typically open about sharing their experiences, it was important for them to have a protected safe space where they could connect with other Global Majority women and “people that just get it” (Participant feedback form). Several women lived in non-diverse areas and had specifically sought out a group with a diverse demographic. The group also celebrated cultural diversity through the mix of Global Majority backgrounds present, ensuring no one felt singled out.

> “It was nice to just be able to relate to everyone, feel included, feel seen” (FG3)

Aspects of culture and ethnicity sometimes came up naturally as part of conversations, but these threads often remained implicit in conversations around shared experiences. Facilitators used inclusive and culturally open songs from a range of different languages, as well as incorporating specific aspects of participants’ cultural backgrounds in activities where possible. Nevertheless, some participants desired more explicit discussion of cultural identity in relation to motherhood and further sharing of cultural songs.

> “I feel like, actually, what could be nice is touching more on [cultural diversity] in the group questions maybe. I don’t feel like we ever talked about our backgrounds.” (FG1)

### 2.3 Nurturing environment supporting connections

The supportive intervention environment provided participants with a therapeutic space for sharing aspects of their daily lives, discussing their personal wellbeing and offloading emotions related to motherhood. Facilitators fostered a sense of safety and equalised the dynamic of the group by openly sharing their own experiences, checking in on participants and providing hands-on support with infants. The comfortable nature of this environment enabled participants to develop strong and meaningful connections with each other, enhanced by their shared experiences and collective participation in music-based activities.

> “It was just a really nice, warm, fuzzy space, I think, to connect with other mothers” (FG1)

Participants also felt free to engage authentically in the sessions, addressing their own needs and the needs of their infants without any judgement.

> “there genuinely was no pressure if your kid was kicking off … I felt everyone could just be” (FG2)

Nevertheless, some participants wished for more engagement with other women outside the sessions, such as via group chats, which could be encouraged by facilitators in future.

### 2.4 Accessibility and logistical considerations impact outcomes

The intervention venue and its surroundings significantly impacted the enjoyment of the sessions. A nearby park or café and other activities to join enabled participants to further build connections and meaningfully fill their day. Running the intervention across different areas of the borough increased uptake and reach, with participants citing the accessibility of the location as a key factor influencing their decision to take part.

Additionally, participants emphasised the importance of more widely advertising the intervention to increase awareness and diversify the mix of ethnic groups attending. Participants found out about the group via community centres, healthcare professionals, general searching and newsletters, but future advertising could focus on GPs, hospitals, antenatal classes, midwife appointments, online community forums and apps. Challenges around publicising the intervention were discussed by both women and facilitators, with some instances of unclear messaging and misinterpretation. Future advertising could provide additional clarity on the content to manage expectations.

> “I think the ‘music’ in the title is misleading, because it made it sound quite central” (Interview)

Finally, although participants felt that the length of each session was appropriate, future iterations of Tune into Motherhood could consider a longer series of sessions and a larger group of participants to further enhance the intervention’s impact.

## Discussion

This paper describes the co-development and preliminary evaluation of a participatory music and facilitated discussion intervention supporting the mental health of Global Majority postnatal women in Lewisham. The key goals of Tune into Motherhood, which were shaped by the long-term outcomes from the ToC map, relate to wellbeing, self-belief, connection, mother-infant bonding, access to self-care tools and awareness of other support services. The preliminary evaluation data confirms these outcomes, with women feeling happier, better able to cope, less isolated, more confident and equipped with skills to use in their daily life. The prominent reduction in the percentage of women with clinical mental health symptoms post-intervention indicates the potential of Tune into Motherhood to positively impact mental health and quality of life. These outcomes align with previous research on participatory music interventions for perinatal mental health, where women have reported reduced postnatal depression, anxiety and stress symptoms [31], increased social connectedness [44] and greater singing confidence and repertoire [45]. Various similarities in underlying mechanisms are also evident, including an accessible and non-judgemental space, empathic facilitators, shared experience of motherhood, exploration of self-identity, sense of purpose and feelings of joy [46–49]. Although prior research has typically focused on women with postnatal depression, this study highlights the variety of wellbeing outcomes specifically for women with diverse demographic characteristics and mental health needs.

Several characteristics of Tune into Motherhood aim to address existing inequalities in perinatal mental health provision. By being exclusively for Global Majority women, the intervention offers a safe and trusted space to feel seen, acknowledge shared experience and offload feelings. Women can also discuss the influence of culture on motherhood and learn about other cultural approaches to parenting, which may be important aspects of culturally informed care [17]. The environment is further enhanced by empathic facilitators and volunteers from Global Majority backgrounds, who are carefully chosen due to their own lived experiences of motherhood. This validating peer-support approach aligns with the preferences of Global Majority women for care to be provided by individuals with cultural awareness or similarity in background [17].

The music-based activities in Tune into Motherhood may also play a role in tackling health inequalities. First, the wide range of activities included and the non-restrictive nature of music ensure that the group can resonate with diverse women. Participants found that the music provided an alternative medium for expressing feelings and releasing embedded emotions, which may in turn enable more meaningful discussions and complement the psychosocial activities. Prior research has similarly emphasised how music can offer an alternative platform for expression, resonation, reflection and identity formation, both on a personal and community level [25]. For example, Levstek and Banerjee [26] explored how an inclusive music programme provided underserved young people with a non-verbal tool for self-expression and self-exploration, contributing towards the development of greater self-awareness and emotional competence. Furthermore, the inclusion of music-based activities could help to mitigate some barriers related to mental health stigma. Only a small minority of women attending the intervention declared a mental health condition, despite 60% having clinical mental health symptoms, which mirrors the high rates of symptom masking among Global Majority women in prior research [2, 15]. Music-based interventions could help to support women in safer, less medicalised contexts by facilitating conversations around mental health and increasing awareness of support options [24].

Finally, musical activities can create a sense of togetherness and community, mitigating some of the determinants of poor mental health related to loneliness and social isolation. Participants developed strong and meaningful friendships through their similar experiences and engagement in shared collaborative activities. Prior research has highlighted how singing can lead to a faster improvement in subjective closeness to group members than non-singing creative classes [50], which could be partly explained by reduced feelings of self-consciousness. In the context of Global Majority communities, musical activities may also help to create a sense of solidarity among women from diverse backgrounds and provide a platform for expressing shared feelings of hope and despair [25]. Overall, the current study highlights some of the possible mechanisms underpinning the impact of music-based interventions on underserved perinatal communities and the importance of explicitly co-developing their content to increased participant diversity and address health inequalities.

Several recommendations for improvement were also highlighted by participants. Limited marketing resources, the use of different venues, the relatively short-term nature of the intervention and challenges attending with a young infant have led to relatively small cohorts of women attending. Recent research on access to musical care activities for underserved communities during the beginning of life has identified a reliance on specific social networks for advertising and a lack of culturally diverse marketing material [29]. In future, activities to increase uptake could include collaboration with faith leaders, advertising in places of worship and conducting drop-in taster events at community venues, in addition to marketing through hospitals, antenatal classes, social media and websites. These strategies could also help to diversify the mix of Global Majority backgrounds present, as most participating women identified as Black African, Black Caribbean or Black British. Another barrier to uptake from the ToC workshops concerned feeling intimidated by the use of musical content, which was mirrored by intervention participants during the focus groups. Although the advertising aimed to mitigate this by using clear language and emphasising that musical expertise was not required, wording could be further considered in future to manage potential expectations and anxieties about the group.

In addition, several key learnings were identified in relation to the process of co-developing a culturally informed music-based intervention. The ToC workshops were beneficial for engaging stakeholders with different expertise and framing discussions around the intervention in a logical and visual way. However, future work could aim to engage more participants with lived experience in the workshops. Additionally, a larger-scale evaluation of Tune into Motherhood could use the ToC as a framework for developing the design by mapping process and effectiveness measures onto the proposed outcomes. The intervention development and delivery process was facilitated through a collaboration with an established service (SEL Mind). By leading on the practical aspects of the intervention, such as advertisement, booking venues and safeguarding procedures, and facilitating the psychosocial components of the sessions, SEL Mind were integral to both the implementation and effectiveness of the group. This was further supported by an interdisciplinary project team and wider advisory board to incorporate both academic and practice-based expertise across the domains of perinatal mental health, health disparities, musical care and psychosocial facilitation. Nevertheless, future projects could consider earlier consultation with a greater number of local organisations to explore pathways to increase traction and uptake of the intervention.

Future work could explore how to integrate music into other existing perinatal services for Global Majority women across different areas of the UK, including the cultural and contextual modifications required. As part of this, research could investigate how culturally informed music-based interventions for perinatal mental health can be effectively scaled, spread and sustained in UK contexts, such as through process evaluations or applying methods and frameworks within the field of implementation science. In the context of Lewisham, some capacity building and onboarding of other facilitators has already begun, but it would be valuable to explore whether community members and previous participants could be upskilled to deliver the group to create a more self-sustaining model. Finally, future research could consider the benefits of combining music and facilitated discussion in mental health support groups more widely, including how the two activities can amplify each other and for whom they might work best.

## Limitations

One limitation of this study is the small sample size, so the statistical analysis was underpowered and findings should be interpreted with caution. A larger-scale pilot of Tune into Motherhood would further elucidate the potential benefits of the group. Furthermore, the intervention was developed within a specific community context, following the principles of place-based care. Therefore, this research lacks generalisability to other Global Majority communities across other UK and global contexts. The term “Global Majority” was chosen to align with the decolonisation of language related to race [8], but this terminology still retains some of the limitations of other terms, such as BAME and ethnic minority [51]. Although Tune into Motherhood aims to acknowledge the diversity of cultural backgrounds within the Global Majority, it is important to consider these cultural nuances in more depth.

## Conclusion

This research demonstrates the potential of a co-developed, collaborative and culturally informed participatory music-based intervention for supporting the perinatal mental health of Global Majority women. Future community interventions for perinatal mental health should consider these principles, in addition to the possible benefits of integrating music-based activities, to address prevailing inequalities and work towards more equitable outcomes for Global Majority women.

## Data Availability

The data from this study include personal information and participants did not consent to their transcripts or questionnaire data being publicly shared in full. Additionally, the study contains a small number of participants, so data sharing could lead to identification. Therefore, the data from this study cannot be shared publicly. De-identified data corresponding to the results reported in this article may be made available only upon reasonable request to the University of Roehampton, where the data is held. To request access, please contact Lottie Anstee or the University of Roehampton Research Integrity and Ethics Committee.

## Acknowledgements

We would like to thank everyone who contributed to the development of the intervention, including the interdisciplinary advisory board members, project consultants and stakeholders who participated in the Theory of Change workshops, for their invaluable support and input. This includes: Alice Bowmer (Goldsmiths, University of London, UK), Pauline Cross (Consultant Midwife in Public Health, Lewisham, UK), Julian Knight (Creative Futures, UK), Bonnie McConnell (School of Music, Australian National University, Australia), Akilah Muhammad (Maternity and Neonatal Voices Partnership for Lewisham, UK), Juney Muhammad (Independent mental wellbeing consultant and practitioner; Front Room Therapy CIC, UK), Professor Ruth Oshikanlu MBE (Abule CIC; Tune In To Your Baby; School of Health and Medical Sciences, City St. George’s, University of London, UK), Professor Rosie Perkins (Centre for Performance Science, Royal College of Music, London, UK), Vanessa Stansall (Creative Futures, UK) and Kate Valentine (Singing Mamas, UK). We would also like to acknowledge the significant work of the facilitators during the development and ongoing delivery of the intervention, including Diversity Matters facilitators Chantelle Adonai and Katie Martin. Finally, thank you to all the women who participated in Tune into Motherhood and provided feedback as part of the evaluation.

## Supporting information captions

**S1 Appendix.** Agenda for the three participatory Theory of Change (ToC) workshops.

**S2 Appendix.** Question guides for the participant and facilitator focus groups and interviews.

**S3 Appendix.** Further details about the intervention, following the TIDieR checklist (Hoffmann et al., 2014).

