## Supplementary material for "Integrating participatory music into a psychosocial support group for the mental health of Global Majority postnatal women in South East London: intervention co-development and evaluation": S1 Appendix

### S1 Appendix. Agenda for the three participatory Theory of Change (ToC) workshops.

The aim of the workshops was to co-develop a ToC which describes the impact and pathways to impact of a music-based intervention for Global Majority perinatal women in Lewisham, the components of the intervention that will help to achieve this impact and the necessary assumptions (facilitators and barriers).

| **SESSION 1** | | | | |
|---|---|---|---|---|
| 09.00 | 5 min | **Welcome** | Whole group | Introduction and welcome to ToC meeting |
| 09:05 | 15 min | **Introduction** | Whole group | Short round of participant introductions |
| 09.20 | 10 min | **Overview of project** | Whole group | Short presentation of work so far |
| 09.30 | 15 min | **Introduction to ToC** | Whole group | Short presentation on the ToC process and activities during the workshop |
| 09:45 | 20 min | **Brainstorm to understand the potential for a music-based intervention for perinatal women in Lewisham** | Small group | What are the opportunities for developing and implementing a music-based intervention for Global Majority perinatal women in Lewisham?<br>What are the challenges and barriers?<br>How would this work with existing programs/ fundings structures? |
| 10.05 | 5min | **BREAK** | | |
| 10.10 | 20 min | **Brainstorming (cont’d)** | Whole group | Feedback from small groups |
| 10.30 | 20 min | **Impact** | Whole group | What would success look like for a music-based intervention for Global Majority perinatal women in Lewisham (impact) and what can the project achieve (long-term outcomes)? |
| 10.50 | 10 min | **Wrap up and next steps** | Whole group | |
| 11:00 | | **CLOSE** | | |

| **SESSION 2** | | | | |
| --- | --- | --- | --- | --- |
| 09.00 | 15 min | **Welcome and brief review of last workshop** | Whole group | |
| 09:15 | 30 min | **Development of an outcomes map** | Small group | What are the short-, medium- and long-term outcomes that need to be in place to achieve the impact? |
| 09.45 | 20 min | | Whole group | Feedback from small groups |
| 10.05 | 5min | **BREAK** | | |
| 10.10 | 30 min | **Developing the programme components/ activities** | Small groups | What does the programme need to do to achieve the outcomes and impact? |
| 10.40 | 15 min | | Whole group | Feedback from small groups |
| 10.55 | 5 min | **Wrap up and next steps** | Whole group | |
| 11:00 | | **CLOSE** | | |

| **SESSION 3** | | | | |
| --- | --- | --- | --- | --- |
| 09.00 | 5 min | **Welcome and brief review of last workshop** | Whole group | Describe the process between workshops and present the ToC map |
| 09:05 | 30 min | **Reviewing the ToC map and identifying assumptions** | Small groups | Review the ToC map so far with prompt questions for reflection – including possible assumptions that need to be added |
| 09.35 | 20 min | | Whole group | Feedback from small groups |

| | | | | |
|---|---|---|---|---|
| 09.55 | 5min | **BREAK** | | |
| 10.00 | 30 min | **Additional activities** | Small group | Unpack additional activities not previously discussed (e.g., supervision, capacity building and engaging communities) |
| 10.30 | 20 min | | Whole group | Feedback from small groups |
| 10.50 | 10 min | **Wrap up and next steps** | Whole group | |
| 11:00 | | **CLOSE** | | |
