## Supplementary material for "Integrating participatory music into a psychosocial support group for the mental health of Global Majority postnatal women in South East London: intervention co-development and evaluation": S2 Appendix

### S2 Appendix. Question guides for the participant and facilitator focus groups and interviews.

#### <u>Questions for intervention participants</u>

##### Initial impressions and reflections

1. How did you find out about the Tune into Motherhood group and what motivated you to decide to attend?
   - Was music-making or listening already an interest or not particularly?
2. What aspects of the group did you find particularly useful or enjoyable and how do you feel they benefited you and your baby?
   - Did the sessions influence how you felt, how you interacted with your baby or other aspects of your daily life?

##### Musical activities during the sessions

3. What did you think of the different musical activities (e.g., singing, vocal improvisation, musical mindfulness) and how did you find them?
   - Was there anything about the musical activities that you really liked or found particularly useful?
   - Was there anything about the musical activities that you didn’t like?
4. To what extent did the inclusion of these musical activities bring something extra to the sessions, over and above the discussions you had?
   - Do you feel the addition of music hindered you in any way?

##### Connection and inclusion

5. How would you describe the atmosphere of the group and how did this make you feel during the sessions?
   - Did you feel supported and comfortable to share your experiences?
6. Do you feel that participating in the group helped you connect with other parents from diverse backgrounds during and outside of the sessions?
   - Do you think music has a role in helping to develop these connections?

7. To what extent do you feel that the group addressed cultural sensitivities and inclusivity through the discussions, activities and set-up of the sessions?

    - How important is it for you that the music and activities in the sessions reflect the cultural diversity of the group?

    - Did the group create enough opportunities for you to share or explore aspects of your own cultural identity through music or discussions?

    - Is there anything we could do to improve how the sessions reflect cultural diversity?

#### Impact beyond the sessions

8. How, if at all, have you been using the activities and resources from the sessions at home, either for yourself or with your baby?

    - How have the sessions contributed towards your parenting journey?

9. Would you be interested in having some support to continue making use of the musical activities from the group after the sessions have ended? Do you have any ideas about what support you would like?

    - For example, would you be interested in meeting up with the other participants after the end of the scheduled sessions to continue some of the musical activities?

### Questions for facilitators

1. To start, could you briefly talk through how you developed Tune into Motherhood and what a typical session looks like?

2. Why was there an interest in incorporating music into the existing Diversity Matters sessions and to what extent did the inclusion of music add to or amplify the discussions?

3. What do you think women thought about the inclusion of music? Did they find it attractive or was there anything about the musical activities that might have been off putting to some (hindering participation)?

4. What about the sessions made them culturally informed (e.g., the discussions, musical activities and/or group set-up) and how did these aspects of the intervention specifically support diverse women?

5. What are the intended benefits of the group for participants in the short-term and long-term (when developing the group) and to what extent were these benefits realised?

6. Did you find that the group was particularly appealing and effective for some participants more than others and, if so, why? What participant characteristics were particularly suited to the music-based intervention as opposed to the discussion-based groups?

7. Which factors surrounding the intervention made it work well (enablers) and what challenges did you encounter (barriers)?

8. What strategies could best support the scalability and sustainability of the group in the long-term? For example, could the intervention work with only one facilitator and what skills would they need?
