## Supplementary material for "Integrating participatory music into a psychosocial support group for the mental health of Global Majority postnatal women in South East London: intervention co-development and evaluation": S3 Appendix

### S3 Appendix. Further details about the intervention, following the TIDieR checklist (Hoffmann et al., 2014).

| Item | Description |
| --- | --- |
| Brief name | Tune into Motherhood, a participatory music and facilitated discussion intervention for the mental health of Global Majority postnatal women |
| Why | The intervention aims to:<br>1. Enhance mental wellbeing, self-belief and confidence<br>2. Build a sense of community, friendship and mutual support that lasts beyond the sessions<br>3. Foster a stronger bond between women and their infants<br>4. Provide practical self-care tools and musical repertoire that women can use beyond the sessions for themselves and their infants<br>5. Empower women and signpost them to other medical, wellbeing and creative services |
| What | • Each week is based around a specific session topic, such as relationships, coping with stress, identity or self-care<br>• Participants are invited to share their experiences and learn various coping strategies through facilitated discussions, check-ins and creative activities<br>• Musical activities (such as learning songs, meditation while listening to music, sound games, song writing and creating a shared playlist) are integrated to introduce session topics, offer alternative modes of expression and amplify some of the intervention’s outcomes |
| Who provided | • Delivered by South East London (SEL) Mind by (1) a trained musician with experience in music workshop facilitation and (2) a SEL Mind facilitator with training in group psychosocial interventions<br>• Both facilitators have lived experience of motherhood and are from Global Majority backgrounds<br>• SEL Mind provides mental health training and the lead musician provides musical training, including observation, shadowing and supervision<br>• One or more volunteers are also present during each cohort |

| | |
|---|---|
| How | Face-to-face and group-based |
| Where | • Different child-friendly community venues, such as community centres, wellbeing hubs, family hubs and museums, across Lewisham<br>• Reputable and well-known venues with accessible transport links and other local amenities are preferred |
| When and how much | 5 weekly sessions lasting 1.5 hours each |
| Tailoring | • Content flexibly adapted in-the-moment by facilitators according to women’s needs, preferences, moods and confidence levels<br>• Examples include adapting the length of time on a particular activity, adding to or changing the musical activities and empowering more confident women to lead a particular song |
| Modifications | • Content iteratively evaluated, amended and added to over time based on women’s responses and the activities that they resonate with most, but no substantial changes made over the course of the study<br>• Examples include replacing songs or adding new creative activities |
| How well | Fidelity and adherence have not been formally assessed, but a content guide is used to ensure the intervention is delivered as planned |
